# *If it’s good enough for Queen Victoria…: Autistic people’s* management of menstrual pain – evidence from the Autism from Menstruation to Menopause longitudinal qualitative study

**DOI:** 10.64898/2026.11.30.26369275

**Authors:** Rebecca Ellis, Harriet Axbey, Ami Nisa, Krysia Emily Waldock, Kathryn Williams, Abigail Wilkins, Selena Caemawr, Madeleine Sinfield, Kay Ribbons-Steen, Willow Holloway, Monique Craine, Hazel Lim, Christina Nicolaidis, Amy Brown, Aimee Grant

## Abstract

**Background:** Autistic people experience inequalities in healthcare, including reproductive and sexual health. This paper explores how Autistic people manage menstrual pain and the factors influencing these choices.

**Methods:** This paper is part of a qualitative, longitudinal study in which Autistic adults who were assigned female at birth are interviewed biannually about their reproductive health experiences. Qualitative data, from 88 participants in 135 interview transcripts, was thematically analysed.

**Results:** Our analysis generated two themes. First, self-management of pain, spoke about how participants perceived and communicated about their pain, and choices of pain relief. There were limited pain relief options. Commonly used coping mechanisms were heated items and resting. The experience of pain was often normalised. The second theme, medical management and technology, discussed contraception, period products, medication and healthcare systems. There were mixed results as to whether contraception helped with pain. There were several comments about pain being dismissed by healthcare professionals.

**Conclusion:** The findings suggest that Autistic experiences can impact period pain relief choices. Further research is needed to understand Autistic pain and to identify and reduce barriers to accessing support. Resources are also needed to help Autistic people, and their supporters, to recognise, interpret and communicate pain experiences.

**Lay abstract:** *Why was the study done?:* Periods are known to be painful for most people. Little is known about how Autistic people cope with period pain. We wanted to know how Autistic people experience period pain and what they do to cope with it.

*What did the researchers do?:* Our research team has Autistic researchers and Autistic community members. This study is part of a bigger project interviewing 100 Autistic participants about their reproductive health. As part of this, we asked them to reflect on pain around their period and what they did to cope with this. Interviews were transcribed and analysed for key themes.

*What did they find?:* We created two themes from the data. Firstly, ***self-management of pain***, spoke about how participants perceived and communicated about their pain, and what techniques they used for pain relief. It was difficult for some to know if their pain was “typical” or not, whilst others tried to continue their usual daily routines. Having multiple health conditions also complicated identifying what was causing pain and limited pain relief options. Commonly used coping mechanisms were reducing social expectations, using heated items, and resting. Secondly, ***medical management and technology***, discussed contraception, period products, medication and healthcare systems. There were mixed results as to whether contraception helped with pain. Internal period products such as tampons often increased menstrual cramps and so were avoided. There were several comments about pain being dismissed or normalised by healthcare professionals.

*What do the findings mean?:* The findings suggest that Autistic experiences, such as differences in maintaining body temperature, can impact period pain relief choices. Barriers to accessing pain relief through healthcare need to be addressed. Autism-specific resources are needed to give Autistic menstruators the knowledge and support they need to better cope with period pain and reduce period stigma.

## Introduction

Menstruation is the passing of menstrual blood from the uterus, through the cervix and vagina, roughly every month (Thiyagarajan et al., 2024). Menstrual cycles differ in length, duration, bleed heaviness, pain caused and impact on mental health and daily life. Up to 95% of menstruators experience dysmenorrhea (’period pain’) (Chéileachair et al., 2022) to varying degrees of severity, with secondary dysmenorrhea caused by conditions such as endometriosis, adenomyosis, fibroids, Polyendocrine Metabolic Ovarian Syndrome (PMOS) and pelvic inflammatory disease (PID), requiring additional pain relief (Krzemińska et al., 2024). Pharmacological approaches, such as prescribed or over the counter drugs or contraception, are commonly used for pain management, although hormonal treatments are often paired with concerns surrounding side effects and long-term use (Dash et al., 2023). Other common coping strategies include warm compresses and physical exercise (Krzemińska et al., 2024) and less evidence-based options such as dietary supplements (Kirsch et al., 2024).

Autism is a neurodevelopmental difference which impacts how a person processes information and interacts with the world, with a prevalence estimate of 3.2% (Shaw et al., 2022). Historically, there has been a male bias within autism research (Brickhill et al., 2023), impacting those Assigned Female at Birth (AFAB) access to diagnosis and therefore support (Haney, 2016), alongside understanding the AFAB^1^ experience of autism in general. A recent systematic review highlights that menstruation impacts Autistic people socially, physically and mentally, as well as increasing autism-specific experiences such as sensory sensitivities and meltdowns (Ellis et al., 2025). Furthermore, Autistic people may have less access to the ‘hidden curriculum’, the indirect learning of rules and values and perspectives in social environments such as school and work and therefore may be less likely to know what is ‘typical’ in terms of period pain (Ellis et al., 2025). There is some evidence that Autistic people are more likely to experience additional gynaecological conditions such as endometriosis, heavy or painful periods (Bokor et al., 2026) or premenstrual syndrome (PMS) (Hamilton et al., 2011). Although prevalence rates differ, it is suggested Autistic people are more likely to experience Premenstrual Dysphoric Disorder (PMDD) (Groenman et al., 2021), with one estimate suggesting a 92% co-occurrence for Autistic people with learning difficulties (Obaydi and Puri, 2008).

Whilst Autistic people have similar pain thresholds to non-Autistic people (Moore, 2015), they may perceive and communicate about pain differently (Bogdanova et al., 2022). For some this is influenced by alexithymia, difficulty identifying and describing one’s emotions (Kinnaird et al., 2019), interoceptive difficulties (Loureiro et al., 2024), hypersensitivity or hyposensitivity to pain, plus difficulties identifying the source of pain (Kalingel-Levi, 2022). Autistic expressions of pain are not the same as neurotypical expressions of discomfort and pain (Allely, 2013). Despite this, there is limited research on Autism specific experiences of menstruation (Skommer and Gunesh, 2025), especially that which explores the lived experience of Autistic people with regards to period pain, including perception, communication and management (Gurwinder, 2025). The aim of this analysis was to explore how Autistic people manage their period pain and the factors influencing these choices.

## Methods

This article uses data from the larger dataset of our prospectively registered longitudinal qualitative interview study; Autism from Menstruation to Menopause (AM2M; Grant et al., 2024a). The study consists of 10 creative methods facilitated qualitative interviews with 100 Autistic AFAB people over five years (n≤1,000 interviews). Ethical approval was provided by Swansea University (approval no: 3 2024 7821 7735). This is the first empirical paper using AM2M data.

### Participatory Methods

AM2M was co-designed using a community consultation of 27 Autistic AFAB people (Grant et al., 2024b). We use Community Based Participatory Research (CBPR) methods to co-govern the study with a community council of 11 lay Autistic people (Williams et al., 2025b). Following best practice guidance for CBPR with Autistic people (Nicolaidis et al., 2019), we undertake monthly meetings. Key activities include providing training, co-designing data collection tools and analysing data collaboratively. In undertaking the current analysis, when we were confident that saturation had been obtained in our data set, and it would not be necessary to ask participants further questions on this topic, the first author met with a group of our lay co-authors (AW, SC, MS) three times to collaboratively review and shape thematic categories and discussion points. One co-author also had a 1-2-1 meeting to discuss results (SC). Community council members were involved in sorting codes, combining, reviewing and defining themes as determined in our project protocol (SC, AW, MS) (Grant et al., 2024a). Each time, thematic maps and writing were updated by RE to guide the meetings.

### Positionality statement

The AM2M study has a majority Autistic team of researchers, with Autistic members including the principal investigator, the five research assistants, and a community council of 10 lay people. The team also includes a small number of non-Autistic advisors. We made a conscious effort to diversify our research team. We are from a range of disciplinary backgrounds including Humanities, Human and Health Sciences and Social Sciences. We are also from a range of socioeconomic backgrounds and largely based around the UK without sharing geography. Although we are mostly white, we do have representation from racialised minority backgrounds. Our team also includes those from minoritised gender identities. We are strongly committed to a neurodiversity-affirming view of Autism and are trans inclusive in our work, which impacts the way we engage with our participants and our data. To ensure reflexivity in our research, the core research team keep reflective field notes.

### Participants

We advertised our study on social media and via relevant organisations between January 2024 and May 2025. Participants completed an expression of interest form via the qualtrics platform or by contacting the research team who completed the form on their behalf. We recruited 100 participants (February 2024 to May 2025), aiming for diverse representation of the Autistic community within four participant groups: aged 16-21; aged 22-40 who have not given birth; aged 22-40 who have given birth; and those experiencing perimenopausal symptoms of any age. Eighty-eight of the 100 participants discussed ways in which they managed their menstrual pain. The 12 participants who are not included here may still have experienced pain but chose to speak about other topics in their interviews instead. Demographic information about participants, taken at the time of recruitment then aggregated, can be found in Table 1. Twenty-eight participants who contributed to this paper were diagnosed with at least one gynaecological condition including endometriosis (n=11), adenomyosis (n=4) and PMOS (n=13). The remaining 60 participants had no diagnosed gynaecological conditions. Separately to this, 67 participants who contributed to this paper reported a suspected condition or one which was actively being investigated.

Table 1: Participant demographics at time of recruitment.

### Procedure

Prior to each interview, participants were informed of topics we aimed to explore and given the opportunity to prepare for their interview in advance. In waves 1-3 of data production, participants were provided with a series of templates, including mind maps and timelines, to aid reflection and prepare for their interviews (supplementary material 1). Following feedback that some participants would prefer specific templates, in wave 4 of data production, participants were provided with period themed templates (supplementary material 2), including pain management, based on topics highlighted in existing research (Ellis et al., 2025) and previous interviews. Participants’ decision to be sent a pack in the post and their use of the templates is recorded in Table 2. At the time of analysis, all participants had the opportunity to complete their wave 4 interviews. In total, 363 interviews had been completed prior to beginning the analysis.

Table 2: Pre-Interview Preparation.

### Data Analysis

Due to the extremely large data set (amounting to 281 hours of interview data, alongside 41 written interviews), all interview transcripts were uploaded to NVivo15 and deductively coded by the research team (RE, HA, AN, KeW) for major topics including obstetrics, periods, healthcare and support. Regular analysis training and discussion ensured consistency between researchers, and any changes were discussed and agreed upon in weekly team meetings. The “periods” code had sub-codes of: ***menarche, general reflections on the cycle, impact of periods, stigma, prejudice and taboo, pain (specific to the cycle)*** and ***practical management***, the latter two of which were coded for this paper. The first author (RE) led the initial thematic analysis, coding inductively, line by line, for themes relevant to the research question, using the reflexive process outlined by Braun and Clarke (2021). This process involved familiarisation with the data, generating initial codes, identifying themes across the dataset, then reviewing, refining and renaming themes plus report production (Braun and Clarke., 2021). Lay co-authors were involved in theme identification, reviewing and refining (SC, AW, MS). Multiple lines were attributed to more than one code.

## Results

Two overriding themes were developed from the thematic analysis process (Figure 1). The first, ***self-management of pain*** is split into “Understanding period pain” and “Techniques for self-management”. The second theme, ***medical management and technology*** is split into “Contraception”, “Tracking, technology and products”, “Medication” and “Healthcare professionals and systems”. These are summarised in figure 1.

Figure 1: Flowchart representation of themes and sub-themes.

### Theme 1: Self-Management of Pain

Participants discussed ***understanding period pain***, in terms of their pain tolerance, pain perception, identifying the source of a pain, and the normalisation of this pain by themselves and others. The second sub-theme, ***techniques for self-management,*** outlines the coping mechanisms employed by participants for pain relief, categorised as:

> *‘bed, rest and sensory management’, ‘contact, comfort and distractions’, ‘movement, diet and exercise ‘and ‘mindfulness and routine.’*

#### Sub-theme 1a: Understanding period pain

Participants described barriers they experienced which prevented them from obtaining knowledge and understanding. These barriers included stigma, a lack of professional knowledge surrounding autism, complexities arising from co-occurring conditions, dismissal, and a lack of neurodiversity-affirming care by healthcare, alongside structural barriers. Participants had reduced access to knowledge surrounding periods and experienced the dismissal of their pain by others.

> “…How much of this am I overthinking, if it’s like this for everyone? But …not everyone is completely wiped out for a full week and a bit every month… It was really difficult, because there’s no set parameters for what’s painful and what’s heavy.”

Due to feeling societal pressures and personal expectations, some participants spoke about ignoring their pain in an effort to maintain productivity. As part of this, there were comments about having to ‘deal with’ the pain experienced with participants not wanting to, or knowing how to, rest.

> “I just don’t. I just don’t take care of myself that much. Yeah. I don’t even know what I would do because I don’t do anything”

There were several reports of having a high pain tolerance, as well as an increased perception of one’s own bodily processes, both of which were attributed to being Autistic.

Some of our participants have co-occurring conditions which interfere with their use of medication. Pain management techniques were sometimes adapted to compensate for this.

> “So, I’ve got to lie down on my side. Roughly adjust position until it won’t hurt… I need to find a position that my hyper flexibility and that my arthritis won’t object to.”

It was difficult for a few participants to know what their pain was being caused by, as they were unsure which condition to attribute their pain to.

> “I still don’t know exactly what caused that [pain]. We thought it could have been grumbling appendicitis or it could, now that Crohn’s is in the picture it could have obviously have been that…”

Mental health was described by several participants as having an impact on physical pain, and vice versa.

> “…because my pains are bad-Like the anxiety of it coming up like I can’t even enjoy the good weeks because I’m like oh shit this is coming up.”

Anxiety and feelings of being overwhelmed sometimes increased bodily tension and worsened feelings of pain.

#### Sub-theme 1b: Techniques for self-management

When speaking about managing their menstrual pain, participants reported multiple coping strategies, including rest, movement, dietary and physical-based changes to their routine.

##### Bed, rest and sensory management

Reducing physical activity and increasing rest were the most mentioned personal pain management techniques by participants. This included lying in bed, sleeping, sitting down more frequently or curling up and reducing movement. This also included reducing social obligations which required cognitive or physical effort, as and when they wanted to.

> “I want to be left alone on my period, thanks. Just don’t ask anything of me much for a couple of days. I’ll catch it up.”

Sensory needs were important to consider when choosing pain management tools for many participants. Thermal techniques, such as hot water bottles, electric heat pads and blankets, baths and kinesiology tape, were listed by multiple participants. However, it was acknowledged that increased heat could create sensory discomfort, especially for trans participants who were on testosterone, those with sensitive skin or who struggle particularly with thermal regulation.

> “…I’m really sensitive, it literally temporarily scarred my belly. The heat and the tape together just left red marks that took weeks to go away.”

##### Contact, comfort and distraction

Company from friends, partners and pets was described as comforting. There were several reports of partners offering support through deep pressure massages. Pressure was also controlled through clothing choices, weighted blankets and toys.

> “Something that [PARTNER] does is they’ll sit on me and that really helps. Because I’m like a big deep pressure autistic. We’ve just got… a weighted plush thing and I find that really good on my tummy if my womb hurts.”

Participants described the process of “nesting”, gathering comfort items, such as stim tools and technology, around them. The use of TV shows which participants had already watched, YouTube channels, films and books were frequently mentioned, alongside multiple hobbies including using colouring books and scrapbooking, which were used for distraction and passing time. Several participants remarked that staying at home was preferred and adapted their social calendar accordingly, either by cancelling social events or adapting them to be at their home, and therefore less strenuous.

> “I don’t tend to make plans once my period’s due or once I’m on my period. I tend to just be you can come to me but I’m not coming out the house or I can’t really be bothered to do that.”

##### Movement, diet and exercise

When choosing to exercise, there were a range of activities outlined, which differed in intensity, including swimming, dancing, walking, stretching and yoga;

> “I think just resting a bit as well, like sort of taking a little sort of stretch break and rest when you need to.”

There were mixed comments as to whether exercise was beneficial during this time with most participants preferring to reduce their movement and physical space, i.e.:

> “making myself as small as possible.”
>
> “…I used to try and do exercise, not that I liked exercising, but I was told squats and sit-ups and things like that might help, and that never helped at all…”

One participant engaged in stimming which caused an alternative pain sensation to help with self-regulation, judged negatively by health professionals:

> “…When I talk to doctors about stuff… the dangerous things help me like hitting stones or scratching myself or headbanging walls or hard things, and the doctors don’t seem to like that answer…”

Alongside exercise, participants discussed food and eating habits. Several participants mentioned reducing the intake of certain foods, such as meat and caffeine, which decreased their discomfort. Others noted the importance of staying hydrated, with mixed success as to whether this was achieved. Some listed items which provided them with comfort, such as chocolate and tea. Eating and drinking habits were also adapted, such as taking smaller bites or sips of a drink.

##### Mindfulness and routine

There were several mentions of ‘period routines’, steps which participants would follow during their period. This included preparation for menstruation, such as buying period products or food in advance, alongside knowing which activities to avoid and planning accordingly. No positive comments were made about meditative practices such as mindfulness. Explanations for why mindfulness wasn’t beneficial include it not being useful for an ADHD brain. Another person mentioned a resistance to being told what to do by a meditative app; *“I mean with apps… the guided things, I get the guttural feeling of don’t tell me what to do*.” Participants attempted self-compassion during this time, accepting their circumstances and reminding themselves that the pain was temporary.

### Theme 2: Medical management and technology

Participants also spoke about coping mechanisms which relied on medical input or were technology based. Our second theme, ***medical management and technology***, consists of: *‘contraception’, ‘tracking, technology and products’, ‘medication and medical procedures’* and *‘healthcare professionals and systems’*.

#### Contraception

Contraception was the most frequently noted pain management strategy by participants. This included the combined and mini pill, intrauterine devices (IUDs), the implant and the injection, with a wide variety of reports of whether these benefitted participants or not.

> “I went on the pill… That was actually life-changing…”
>
> “…when I first got my copper IUD that was really intense period pain. I would be on the floor curled up in a ball crying because the pain of that was so intense… There’s less blood and less pain since that’s come out.”

Several participants were against hormonal management, concerned about its side effects or anxious about the medical procedures involved, however it was often framed as the only option for pain relief.

> “But when I’ve talked to doctors before about getting pain relief or getting a hysterectomy, they’ve always gone back to contraception and so I still have the implant…”

#### Tracking, technology and products

Period tracking apps, such as Clue and Stardust, alongside the use of spreadsheets and calendars, were used to help with planning and tracking. A few participants hoped to use these applications to spot patterns in their experiences, to predict their next period and to manage the time prior to this more easily, but as one participant noted “*I didn’t find any of them to be like accurate enough to be useful*.”

One participant mentioned their pain increased with the use of pads. However, more often, internal period products, such as menstrual cups and tampons, were avoided as they caused additional cramps.

> “I’d normally not get terrible cramps… they’d be annoying and I’d take paracetamol and then they’d go away… But then with the cup I ended up like two or three days of like, I was in like the foetal position feeling sick from the pain.”

Three participants mentioned a preference for free bleeding but were only comfortable doing this at home. Choice of period product was sometimes informed by the participant’s choice of contraceptive.

> “…I was on my period and I used a menstrual cup and very painfully it [copper coil] came out when I was changing my menstrual cup and I sat on the shower room floor and just like cried.”

The most frequently listed technological devices were mobile phones for distraction purposes and TENs machines for direct pain reduction. Other products used were typically related to heat, such as electric blankets. Apps such as YouTube and TikTok were referred to for passing time. There were two mentions of handheld gaming consoles used as a distraction from discomfort and pain.

#### Medication

Medication was the largest subtheme, with a large range of prescribed and over-the-counter medications that participants used for pain.

For several participants, the pain relief they were given did not relieve the pain, leading to some avoiding its use. Others used alternative substances for pain medication, such as cannabis, “*Queen Victoria used to use cannabis for her period pain, so that’s why I used to smoke”.* Participants, especially those with co-occurring conditions, described rationing their medication use, with some waiting to feel ***bad enough*** to take it.

> “[partner] will be like, “Have you taken any paracetamol or ibuprofen?” “No, it’s not bad enough yet.” “What do you mean it’s not bad enough yet?” “Well I need to not use them until it’s really, really, really bad,” and then I just don’t use them for the whole cycle because apparently I’m just never in pain enough to allow myself to have earned the right to use them.”

Additional barriers were also attributed to neurotype, such as forgetting to take medication, being unable to swallow tablets and an inertia to act upon needs.

> “I think this is the ADHD in me, I find it really hard to take like, ibuprofen and paracetamol like, I find it really hard to initiate that as a task… So again that doesn’t help because I’m just still in just as much pain and I can’t do the things that would help me…”

Participants amended how they managed pain due to allergies, medications counter-acting their other prescriptions, and pain relief being prescribed already for a co-occurring condition, leading to the participant not being allowed any more.

> “…I’ve been prescribed every pain killer under the sun, but none of them worked except tramadol, but I wasn’t on that for very long because it interacts with another medication I’m on, so I had to stop taking it.”

#### Healthcare professionals and systems

Most comments about healthcare professionals and systems were negative. There were frequent mentions of dismissive behaviour from professionals, reinforcing a stigmatised, misogynistic narrative about period pain being ‘normal’ for those with uteruses. These comments were often gendered, reinforcing that women should be able to deal with menstrual pain, leading to concerns being dismissed or considered; *“…dramatic from their first period.”*

There were limited options in terms of what was offered medically to manage one’s pain, including low strength pain relief tablets and the contraceptive pill being most frequently offered, without alternatives available.

> “…We called 111 [The UK non-emergency medical phone line] pretty much every day just to ask them for advice. And they kept saying, “Keep taking the Pill.” Which wasn’t working.”

A lack of alternatives was particularly unhelpful for trans participants.

> “I called the GP and told them about feeling dysphoric and being trans, and the only advice they could offer me and the only thing they did was to tell me to stay on the pill so that I didn’t have periods. That was their entire advice, they didn’t do counselling, they didn’t do a referral to any service…”

There were other confounding factors for accessing certain pain medications such as allergies, doctors being reluctant to provide stronger pain relief and unwanted side effects.

> “I’m allergic to paracetamol and my daily pain management rules out ibuprofen and like aspirin and all of that. It means that if I have any additional pain that isn’t managed under the naproxen, I have to go to the GP… the GP isn’t always super willing to give…”

There were frequent reports of communication differences between Autistic participants and healthcare professionals. A perceived lack of understanding and support, alongside a feeling of having to advocate strongly only to encounter minimal progress and multiple delays, led some participants to disengage with the healthcare system and attempt to manage their pain alone.

> “I don’t want to say giving up, but accepting it because nothing’s making a difference and I’ve kind of exhausted most of my options. So I think the plan from here is going to be like, just try and look after myself as best as I can and just deal with what happens.”

In terms of medical procedures, there were several participants who had hysterectomies to resolve their pain. Others experienced pain so intensely they wished for menopause to start sooner or for a hysterectomy. One participant’s pain was dismissed, until they were finally allowed the surgery:

> “…I mean obviously I had the surgery, so she finally gave in after I had been begging for years and she was the one to cut me open. And then it turns out I was in stage 4 endometriosis. So, I think she was a bit sort of ashamed…”

Another participant had a hysterectomy denied because of their age, suggesting they, or their partner, might want children in the future.

## Discussion

The aim of this article was to discuss the experiences of menstrual pain, pain management and barriers to pain relief for the AM2M study’s Autistic participants, based on 135 in-depth interview transcripts. In this analysis, our Autistic participants have listed multiple strategies including personal, medical, social and technological, for coping with their menstrual pain. Some well-known strategies, such as mindfulness, were described as ineffective by participants. Alongside this, the social normalisation of pain influenced some participants to try to continue as usual. There were multiple reports in which pain was dismissed or untreated by healthcare professionals, impacting Autistic participants significantly in their daily lives. Below we discuss our findings in the context of knowledge transfer, Autistic-specific experiences, coping mechanisms, and healthcare access, making comparisons to research on obstetric and gynaecological health and menstrual research in both Autistic and general populations.

Our participants reported a broad range of self-management strategies including reducing social and strenuous physical activities, using heated items, stretching, and watching comfort shows for distraction purposes. Some coping mechanisms were arguably more acceptable than others (Marsden, 2023), however, it was rare for self-injury to be caused. A recent systematic review has highlighted that families may not understand Autistic people’s self-management strategies during menstruation and may thus encourage less suitable, or unwanted, coping mechanisms (Ellis et al., 2025). Furthermore, a systematic review of Autistic menopause reported that understanding Autism-specific needs may be beneficial in reducing menopause symptom severity (Grant et al., 2025), which may apply to menstrual pain too. Through a neurodiversity-affirming lens, it is important to understand these self-management techniques as beneficial as Autistic people are experts of their own lived experience (Gillespie-Lynch et al., 2017), and to encourage young Autistic people to use the strategies that help them.

Our Autistic participants reported challenges in understanding their menstrual pain severity. Knowledge transfer may be limited for Autistic menstruators who experience social isolation and are less likely to access the hidden curriculum (Ellis et al., 2025; Cavallini et al., 2025). Therefore, Autistic people may have more of a reliance on peers, family, professionals or the internet, for pain-related knowledge (Kalingel-Levi., 2022) such as what is ‘typical’, how to rate one’s pain and when it is time to seek support. There is also a need to address the stigma surrounding the open discussion of menstruation, for the benefit of all neurotypes. Wiggleton-Little, (2024), identifies that in a general population, shame exists for not coping with gynaecological pain, leading many to neither discuss menstruation openly in the name of menstrual etiquette, nor to ask for support.

Regardless of neurotype, menstruators report concerns surrounding medicinal side effects, non-tailored treatments, dismissal and a lack of further investigation (for example: Wall et al., 2025). Our results demonstrate common pain relief techniques, including paracetamol, ibuprofen or birth control were typically recommended by healthcare professionals and others, rather than enquiring further about the pain experienced. However, our study data suggests that ‘common’ pain management tools, such as heat and over-the-counter medications (Munro et al., 2024), may be less suited for Autistic menstruators, with barriers such as remembering to take them, swallowing medication and inertia. Furthermore, sensory sensitivities have only recently been discussed with regards to Autistic menstruation (Lundy et al., 2024), with no consideration as to how help-seeking behaviours are impacted by additional experiences such as overstimulation (Gray and Durand, 2023).

Individuals with multiple-marginalised identities may also be more likely to experience challenges in the healthcare system (Marmot, 2010). Firstly, although our participants did not explicitly link their negative experiences to their ethnicity, racial disparities in healthcare for Autistic people remain (Lindsay et al., 2024). Secondly, several participants did reflect that menstrual pain was spoken about as a gendered experience, highlighting the need for more equitable care for women and tailored trans inclusive reproductive healthcare as echoed in other literature (Bigalky et al., 2025). Furthermore, there is a clear need for healthcare professionals to better understand the health complexities experienced by neurodivergent people with co-occurring physical conditions and how this impacts their relationship with healthcare (Kiddey and Charlton., 2026). This includes alexithymia, and other co-occurring conditions which could impact one’s perception and expression of pain (Radev et al., 2024). Experiencing barriers to accessing support and dismissal can create a sense of helplessness and avoidance, impacting healthcare engagement (Shaw et al., 2023), including an emotional resignation that people will have negative menstrual experiences without any expectation for the pain to be resolved (Kiddey and Charlton., 2026). Participants referred to the exhaustion that arises from the cognitive management of their healthcare, referred to as *interpersonal advocacy fatigue* by Santhanam and Gurbuz (2026), leading to some participants managing menstrual pain themselves. Autistic people may need additional signposting and support to navigate healthcare, as argued for in relation to Autistic menopause care (Matthews et al., 2025).

## Strengths and Limitations

This paper is informed by lived experience as we are an Autistic AFAB team of researchers and a community council of lay Autistic people. In addition, this paper draws its themes from a wealth of 135 qualitative interview transcripts, bringing light to less discussed topics in the research literature. One third (32%) of the participants who contributed to this paper had at least one diagnosed gynaecological condition (table 1), however, a higher number of participants suspected they had, or were in the process of, seeking a diagnosis for a gynaecological condition (76%), suggesting we may have an over-representation of those with gynaecological pain compared to the UK average. As purposeful sampling was used for our participants, experiences may not generalise to all the Autistic community. Attempts were made to have representation from across the Autistic community, with 29% non-white participants (table 1). Despite these efforts, most of our participants are speaking and don’t have learning disabilities. Further research with non-speaking Autistic people and those with higher support needs may provide insight into the impact of communication differences on accessing and receiving healthcare support.

## Implications for future research

Parental and professional preferences, shaped by external factors such as the behaviour of their Autistic young people, impacts the support prioritised and developed (Ellis et al., 2025). More research is needed on the individual experiences of Autistic menstruators to better support their pain relief, especially for those whose cultural backgrounds create additional barriers to engaging in help-seeking behaviours. There needs to be a more considered effort to remove barriers to, and to reduce disengagement from, healthcare in the Autistic community. Autistic menstruators should also be supported to advocate for themselves (Best et al., 2025) and to be educated on how to rest and manage their pain safely, through self-management strategies that do not assume neurotypicality.

## Conclusion

There are multiple ways in which Autistic people experience, communicate and cope with menstrual pain. Coping mechanisms are physical, social, mental and medical in nature, with variation in how impactful pain relief is. Autistic people may use alternative pain management techniques for menstrual pain, to cope with Autistic specific experiences such as sensory overwhelm. Some of these techniques were developed out of necessity due to a lack of educational or medical support. Most of these techniques are not self-injurious and should therefore be encouraged by supporters and professionals. This paper has highlighted barriers to accessing healthcare for Autistic people who are experiencing significant menstrual pain. Further research should seek to reduce these barriers for Autistic menstruators. Future research is also needed to explore Autistic experiences of period pain and pain management to ensure appropriate neurodiversity-affirming, accessible and gender-neutral resources, such as practical booklets and pain diaries, can be developed.

## Author Contributions

Dr Rebecca Ellis - Conceptualization, Methodology, Data curation, Formal Analysis, Investigation, Writing – Original Draft Preparation, Writing – Review & Editing.

Dr Harriet Axbey - Conceptualization, Methodology, Data curation, Writing – Review & Editing.

Dr Ami Nisa - Conceptualization, Methodology, Data curation, Writing – Review & Editing.

Dr Krysia Emily Waldock - Conceptualization, Methodology, Data curation, Writing – Review & Editing.

Dr Kathryn Williams - Conceptualization, Methodology, Data curation, Writing – Review & Editing, Funding acquisition

Selena Caemawr - Conceptualization, Methodology, Investigation, Writing – Review & Editing.

Madeleine Sinfield - Conceptualization, Methodology, Investigation, Writing – Review & Editing.

Abigail Wilkins - Conceptualization, Methodology, Investigation, Writing – Review & Editing.

Willow Holloway – Conceptualization, Methodology, Writing – Review & Editing, Funding acquisition

Kay Ribbons-Steen - Conceptualization, Methodology, Writing – Review & Editing.

Monique Craine – Conceptualization, Methodology, Writing – Review & Editing.

Hazel Lim – Conceptualization, Methodology, Writing – Review & Editing.

Prof Christina Nicolaidis – Conceptualization, Methodology, Writing – Review & Editing, Funding acquisition.

Prof Amy Brown - Conceptualization, Methodology, Writing – Review & Editing, Funding acquisition

Dr Aimee Grant - Conceptualization, Methodology, Writing – Original Draft Preparation, Writing – Review & Editing. Supervision, Funding acquisition.

## Ethical considerations

The AM2M study was approved by the Swansea University School of Health and Social Care (approval no: 3 2024 7821 7735) on January 16^th^ 2024. Respondents gave consent before starting interviews. All listed authors have given consent for the manuscript to be submitted in its current form.

## Data Availability

Data from the Autism from Menstruation to Menopause study will be made available on completion of the study, via the UK Data Service, for participants who opted in to data sharing.

## Acknowledgements

The authors acknowledge and thank Gemma Williams for conceptualisation and data curation, and Helen Kara for conceptualization and methodology. We also thank our Community Council members who have chosen not to be authors on this paper, and our participants who generously shared their experiences.

## Footnotes

1 In this paper, we employ gender neutral language, which was requested in our prefunding consultation, and reflects the significant prevalence of gender diversity within our community (Walsh et al., 2018).

