## Supplementary figures and images for "*If it’s good enough for Queen Victoria…: Autistic people’s* management of menstrual pain – evidence from the Autism from Menstruation to Menopause longitudinal qualitative study"

### Supplementary file 2

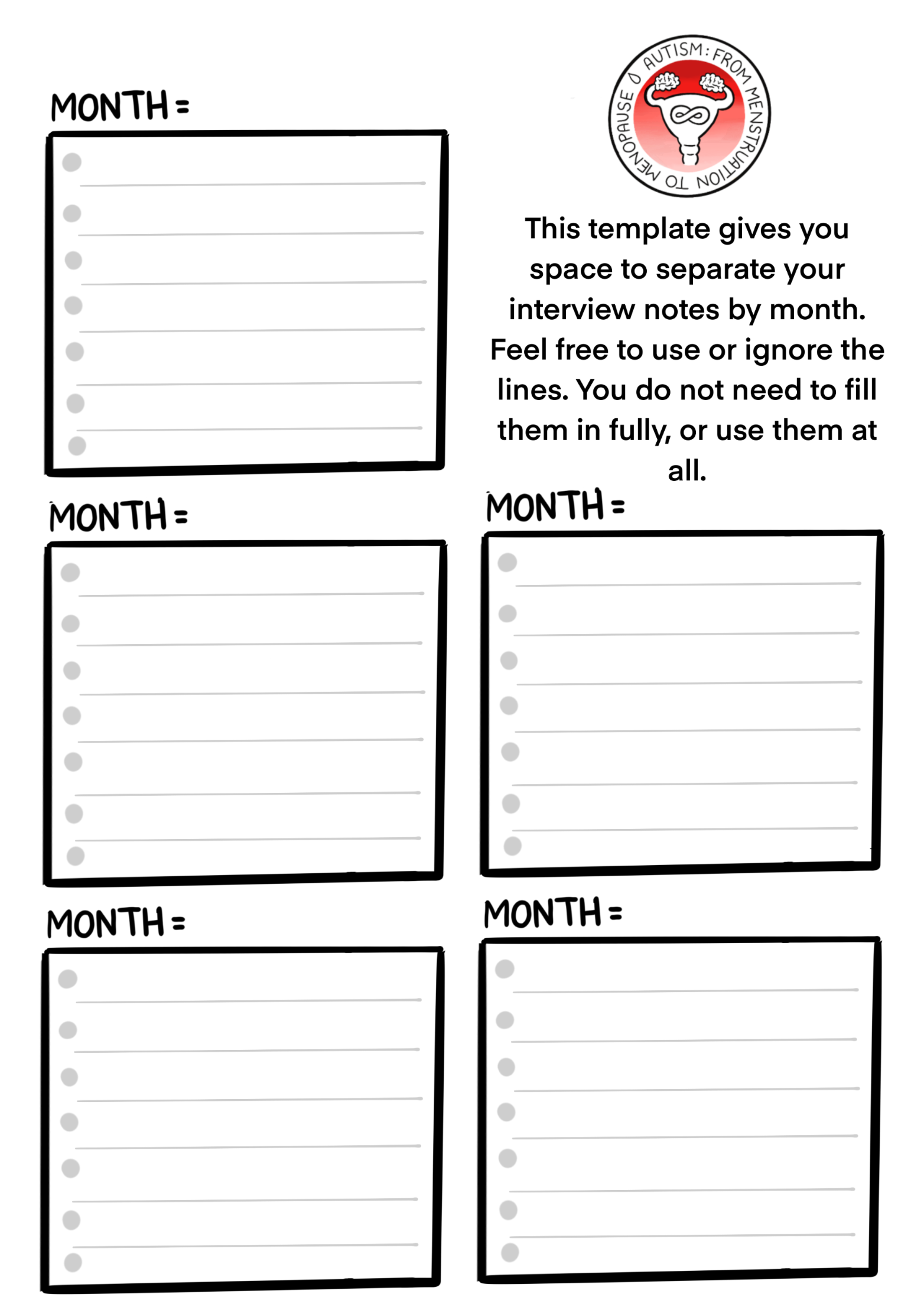

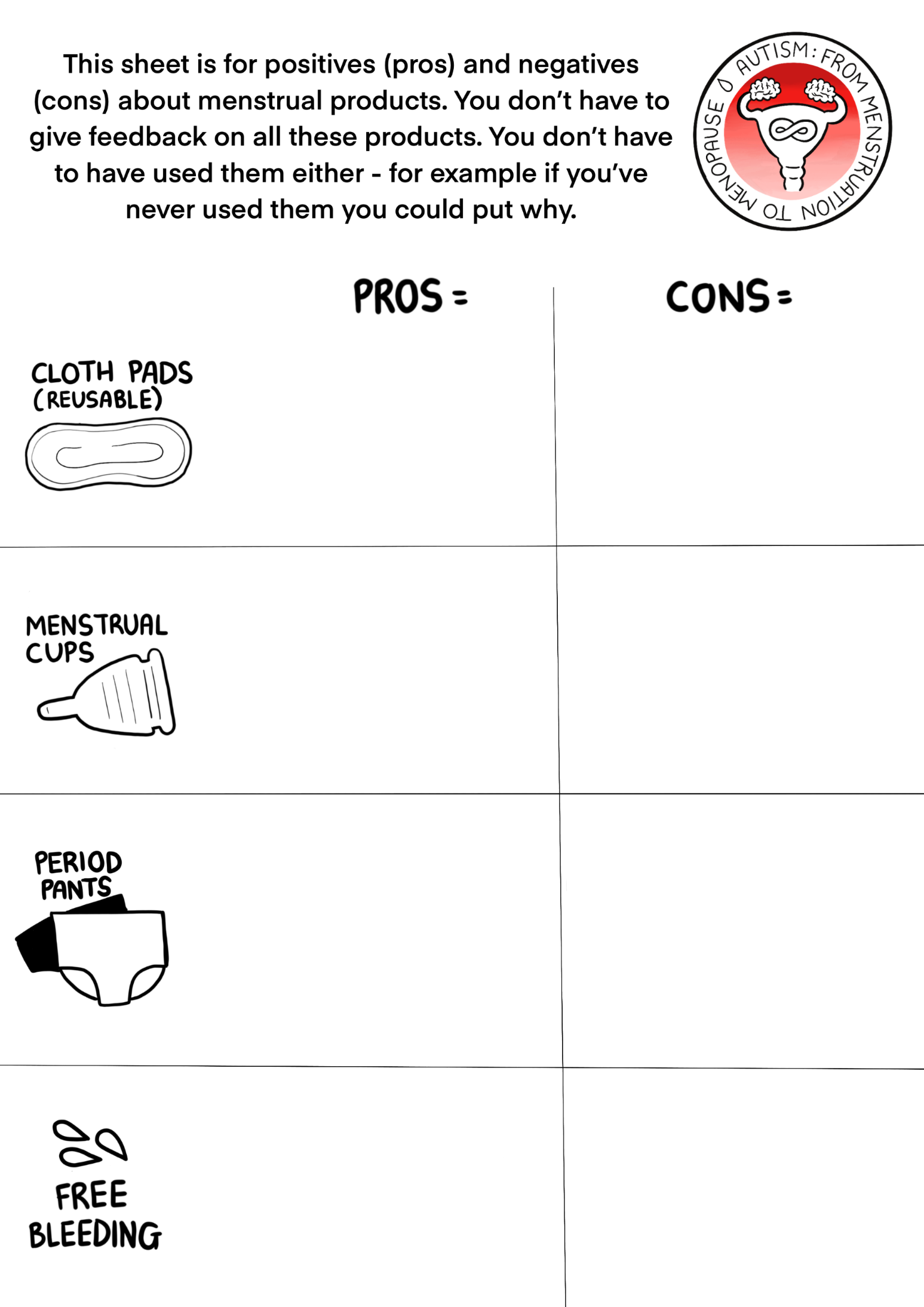

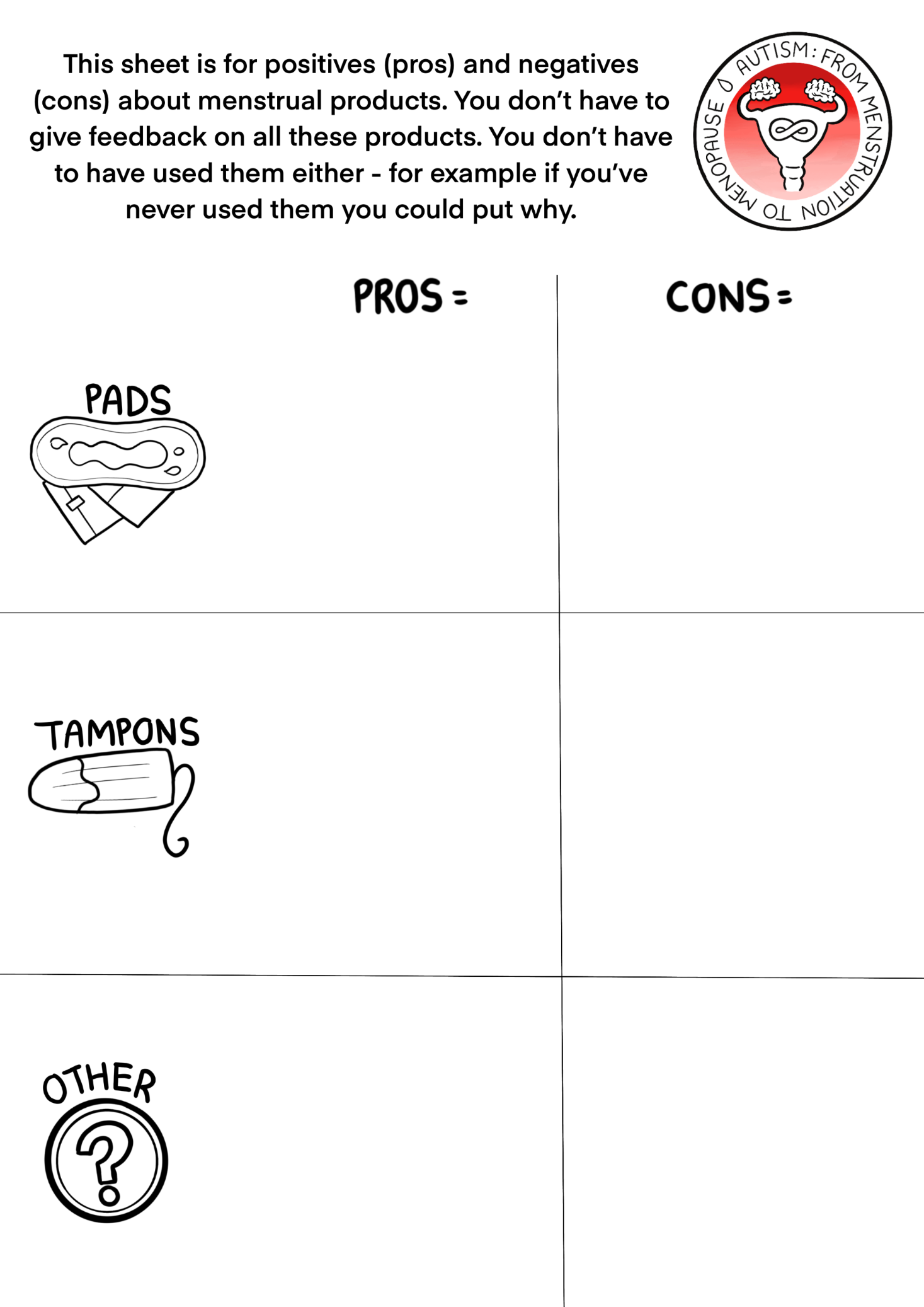

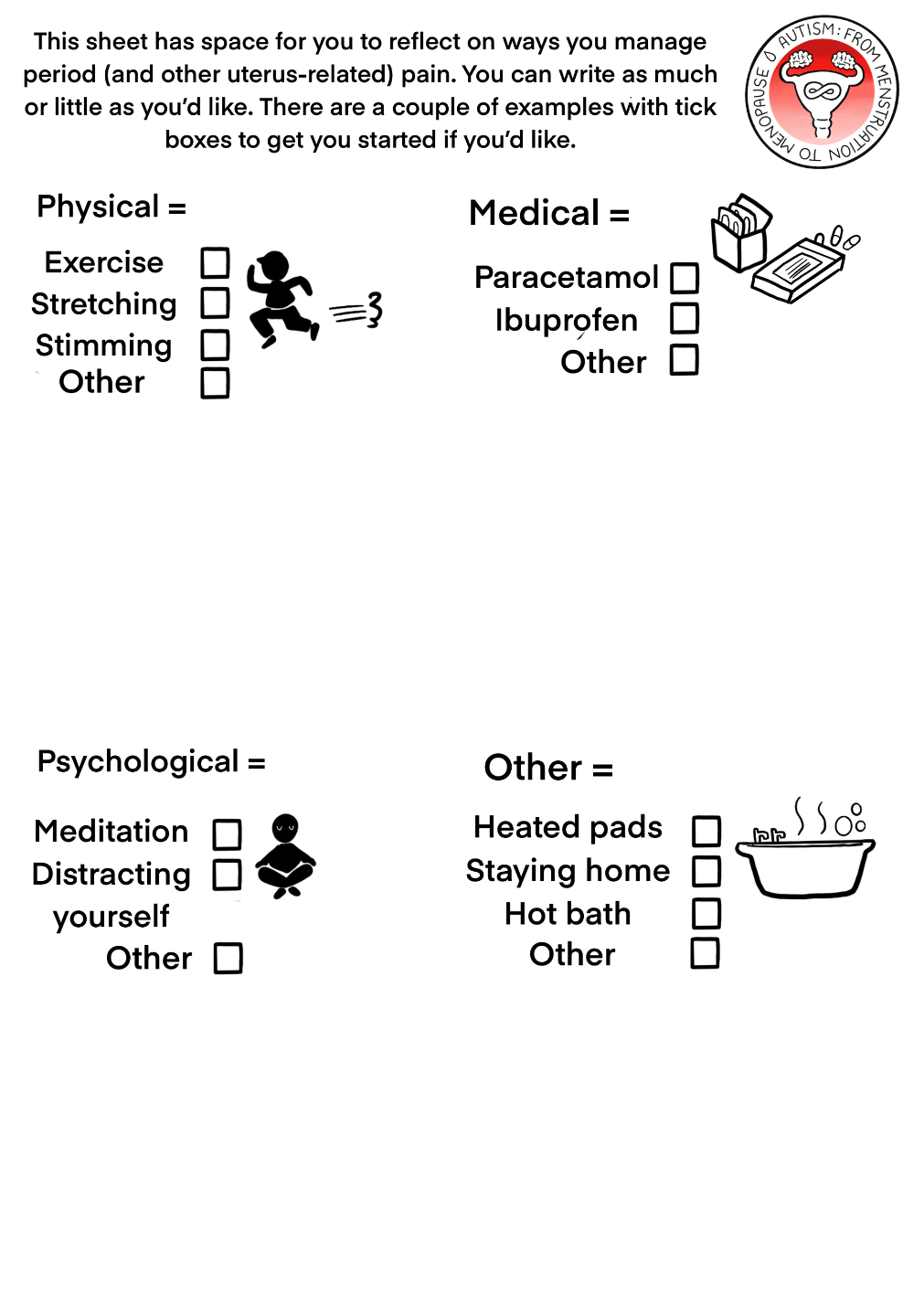
