## Supplementary material for "*If it’s good enough for Queen Victoria…: Autistic people’s* management of menstrual pain – evidence from the Autism from Menstruation to Menopause longitudinal qualitative study": Table 1

**Table 1: Participant demographics at time of recruitment.**

| **Variable:** | **Option:** | **n = 88 (%)** |
| --- | --- | --- |
| **Life Course Stage** | Aged 16-21 | 25 (28%) |
|  | Aged 22-40 Have not given birth | 22 (25%) |
|  | Aged 22-40 Have given birth | 22 (25%) |
|  | Perimenopause/Menopause | 19 (21.5%) |
| **Gender** | Woman | 57 (64.8%) |
|  | Non-binary | 15 (17%) |
|  | Other^1^ | 8 (9%) |
|  | Man | 5 (5.7%) |
|  | Woman/Non-binary | 3 (3.4%) |
| **Diagnostic status** | Diagnosed | 61 (69%) |
|  | Self-diagnosed | 16 (18%) |
|  | Undergoing diagnosis | 11 (12.5%) |
| **Ethnicity** | White | 60 (68%) |
|  | Mixed or multiple ethnic groups | 15 (17%) |
|  | Other ethnic group^2^ | 7 (7.9%) |
|  | Asian or Asian British | 5 (5.7%) |
|  | Black, Black British, Caribbean or African | 1 (1.1%) |
| **Education** | Unsure | 1 (1.1%) |
|  | No qualifications | 7 (7.9%) |
|  | GCSEs | 17 (19%) |
|  | A-levels | 20 (22.7%) |
|  | Undertaking undergraduate degree | 9 (10.2%) |
|  | Undergraduate degree | 22 (25%) |
|  | Postgraduate degree | 12 (13.6%) |
| **Learning disabilities^3^** | No | 79 (89.7%) |
|  | Yes | 9 (10.2%) |
| **LGBTQ+** | No | 60 (68.1%) |
|  | Yes | 28 (31.8%) |
| **Prior pregnancy** | No | 48 (54.5%) |
|  | Yes | 38 (43.1%) |
|  | Prefer not to say | 2 (2.3%) |
| **Number of diagnosed gynaecological conditions** | 0 | 60 (68.1%) |
|  | 1 | 15 (17%) |
|  | 2 | 7 (7.9%) |
|  | 3 | 4 (4.5%) |
|  | 4 | 2 (2.2%) |

^1^Includes minoritised gender identities such as gender fluid, demi-male and other.

^2^Includes other ethnic groups such as Romani Traveller, Jewish and Slavic.

^3^MENCAP definition used (2026).
