## Supplementary material for "*If it’s good enough for Queen Victoria…: Autistic people’s* management of menstrual pain – evidence from the Autism from Menstruation to Menopause longitudinal qualitative study": Table 2

**Table 2: Pre-Interview Preparation.**

| **All AM2M participants** |  |  | Wave 1 (n=100) | Wave 2 (n=89) | Wave 3 (n=88) | Wave 4 (n=84) |
| --- | --- | --- | --- | --- | --- | --- |
|  | Requested participant pack |  | 86  (86%) | 52  (58%) | 43 (49%) | 44 (52%) |
|  | Pre-interview preparation (total) |  | 52  (60.5%) | 43  (82.7%) | 28  (65%) | 28  (63.6%) |
|  | Pre-interview preparation types | Templates used for preparation | 37  (71.1%) | 24  (55.8%) | 15  (53.6%) | 21  (75%) |
|  |  | Other preparation^1^ | 13  (25%) | 16  (37.2%) | 11  (39.3%) | 6  (21.4%) |
|  |  | Templates and other preparation | 2  (3.8%) | 3  (6.9%) | 2  (7.1%) | 1  (3.6%) |
| **Participants discussing period pain** |  |  | Wave 1 (n=53) | Wave 2 (n=11) | Wave 3 (=7) | Wave 4 (n=64) |
|  | Requested participant pack |  | 31  (58.4%) | 7  (63.6%) | 6  (85.7%) | 33  (51.6%) |
|  | Pre-interview preparation (total) |  | 25  (47.2%) | 6  (54.5%) | 2  (28.6%) | 23  (35.9%) |
|  | Pre-interview preparation types | Templates used for preparation | 18  (72%) | 5  (83.3%) | 1  (50%) | 19  (82.6%) |
|  |  | Other preparation^1^ | 6  (24%) | 1  (16.7%) | 1  (50%) | 3  (13%) |
|  |  | Templates and other preparation | 1  (4%) | 0 | 0 | 1  (4%) |

^1^Includes: using notepad provided, using notes app on phone, saving screenshots, sharing photos, bringing items to discuss.
