## Supplementary file 1 for "*If it’s good enough for Queen Victoria…: Autistic people’s* management of menstrual pain – evidence from the Autism from Menstruation to Menopause longitudinal qualitative study"

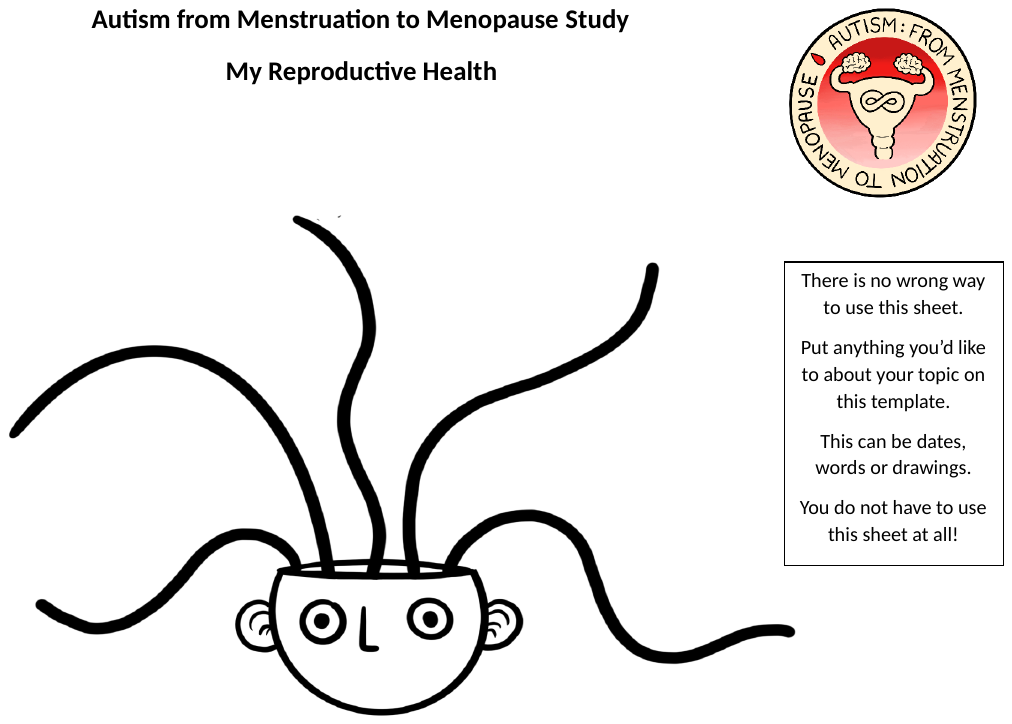

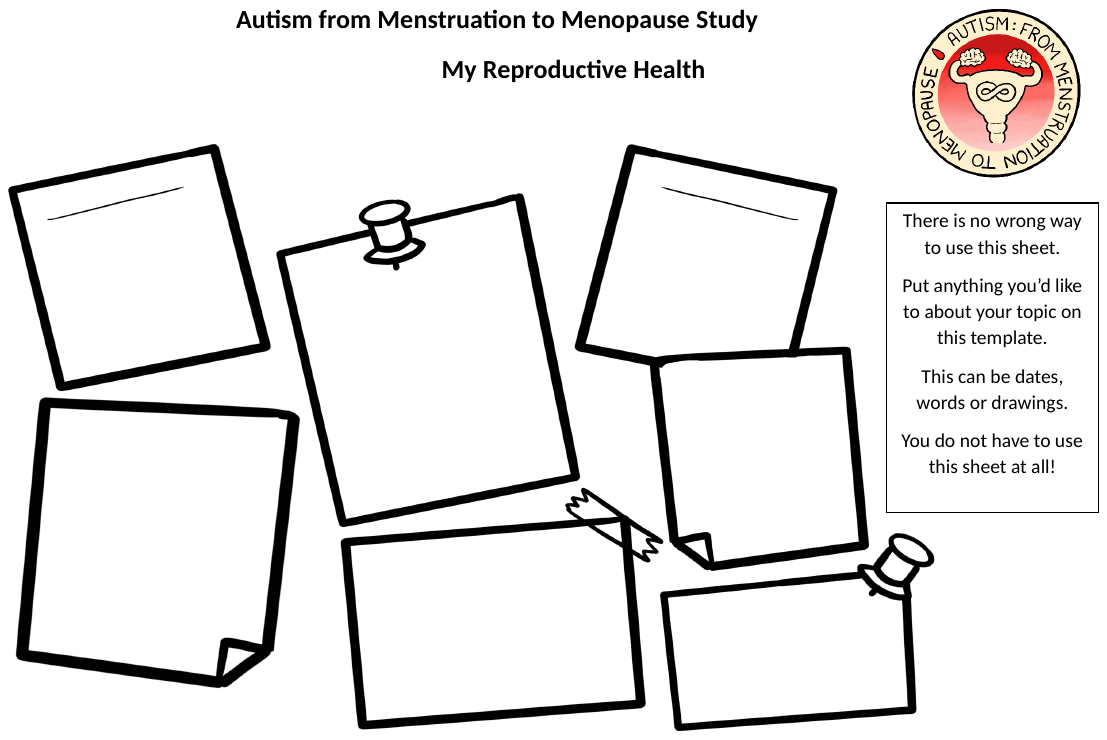

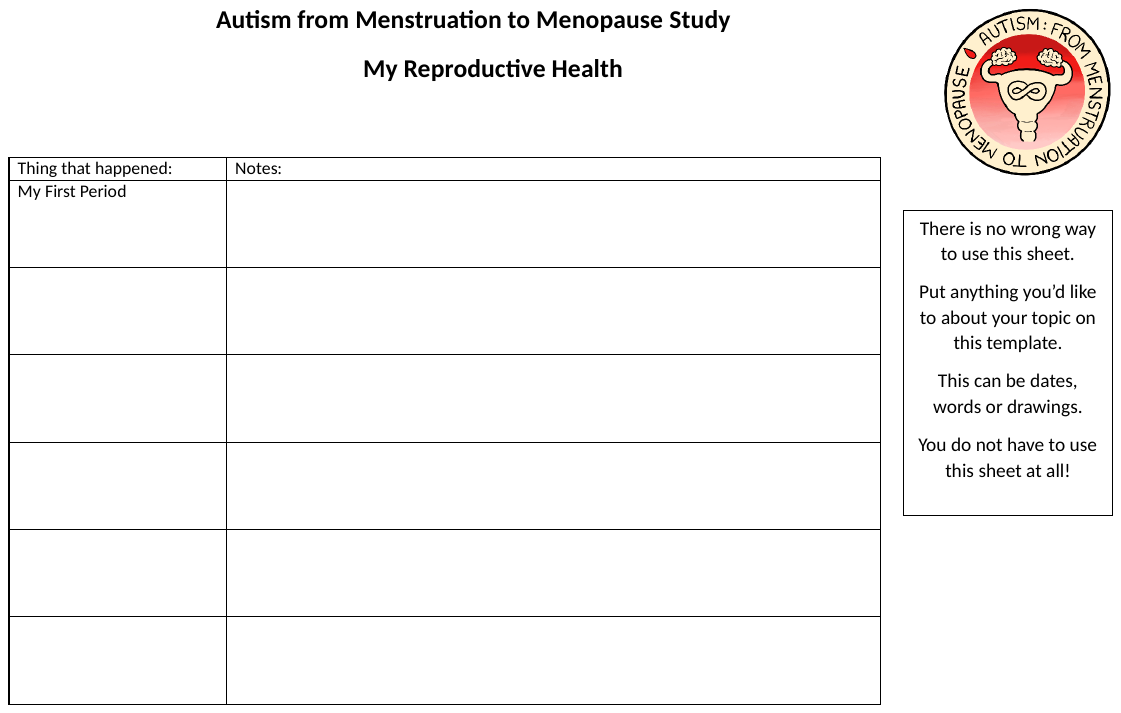

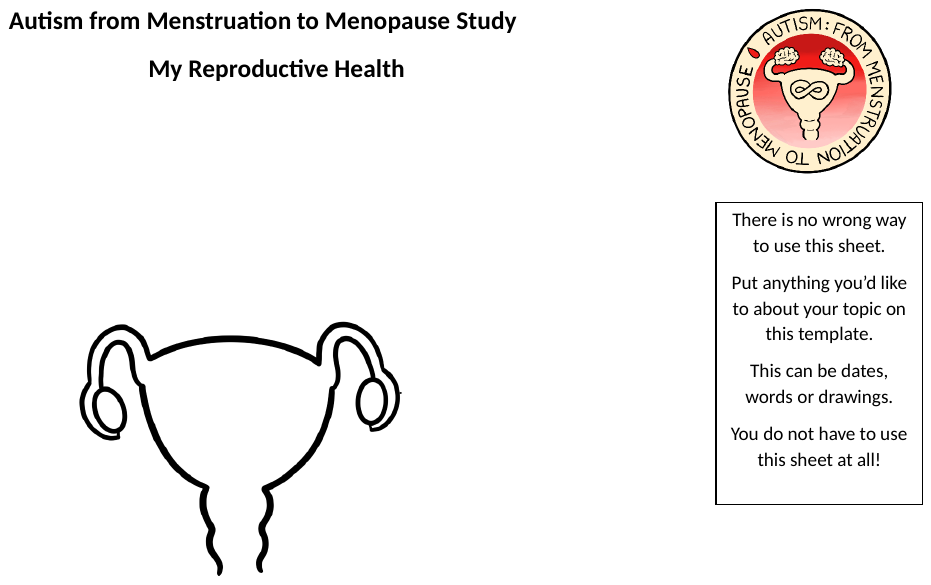

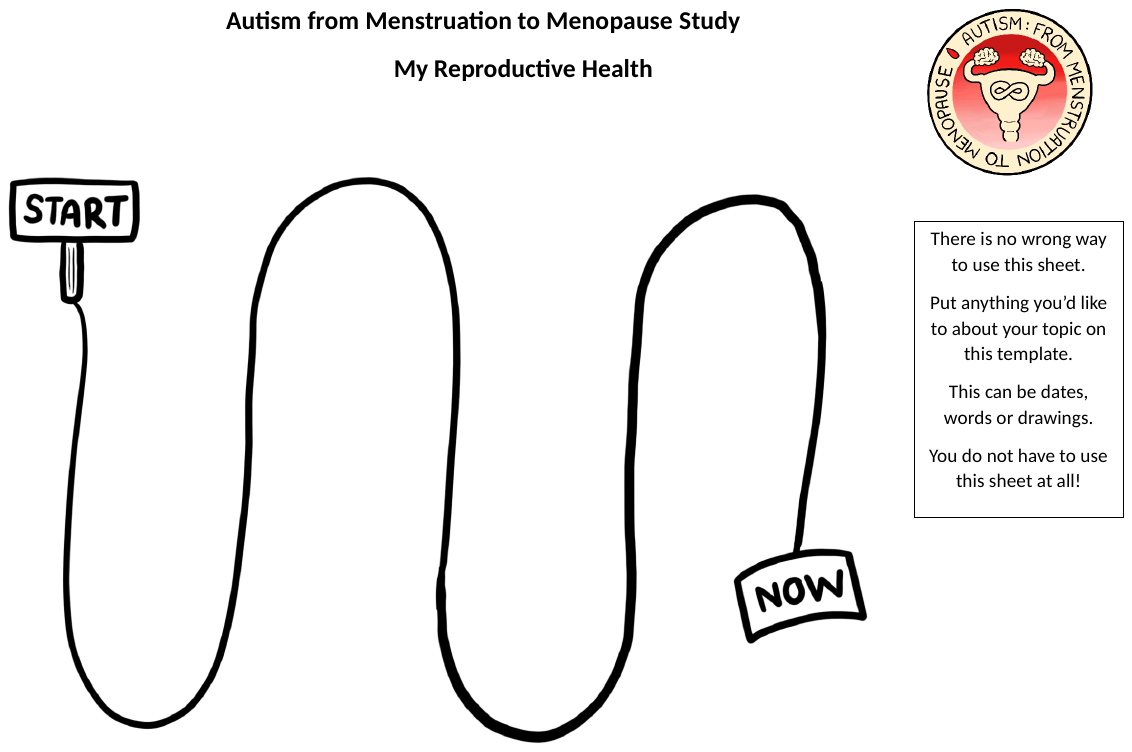
**Autism from Menstruation to Menopause Study**

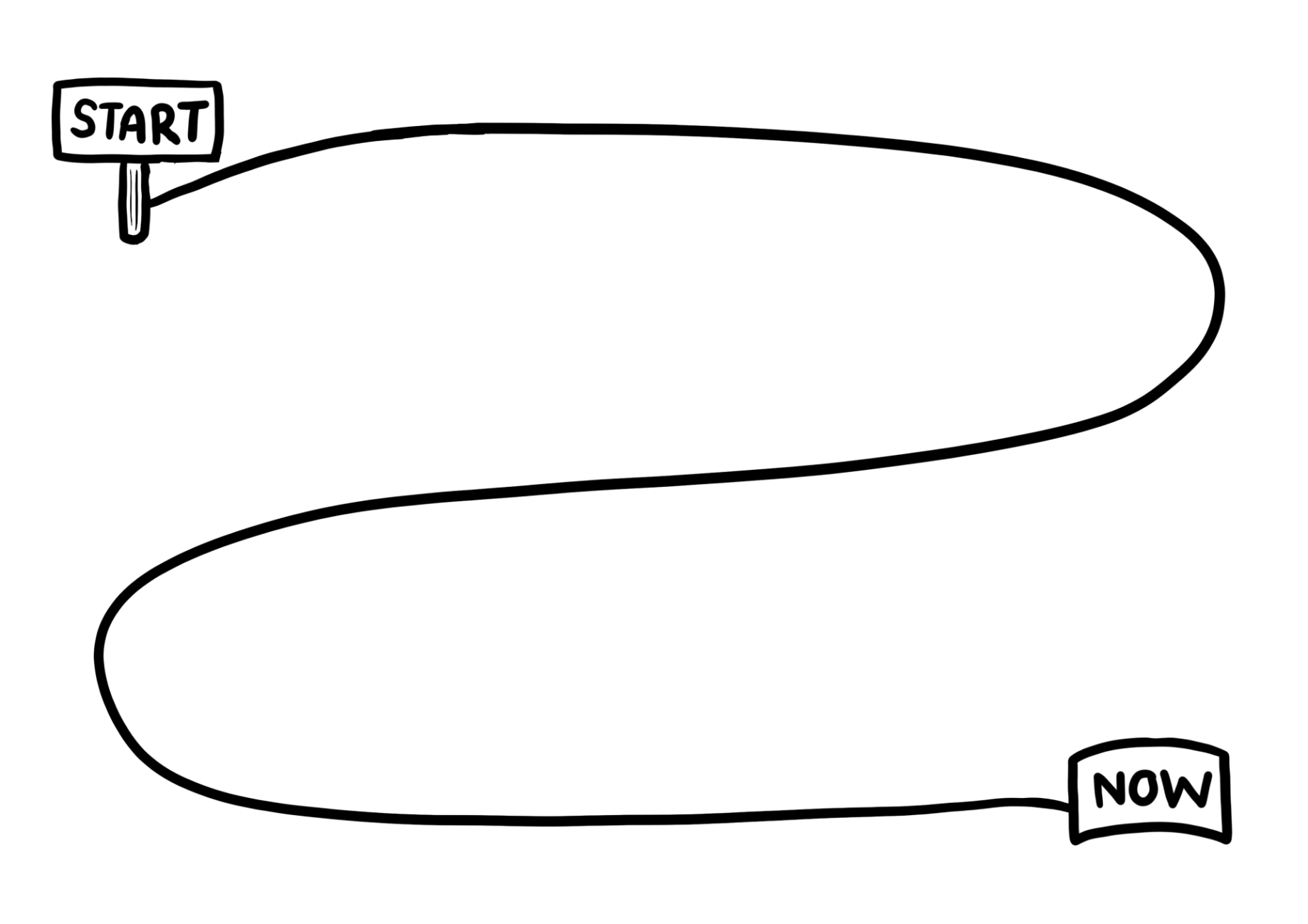
**My Reproductive Health**

There is no wrong way to use this sheet.

Put anything you’d like to about your topic on this template.

This can be dates, words or drawings.

You do not have to use this sheet at all!

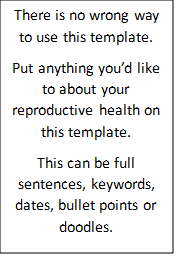

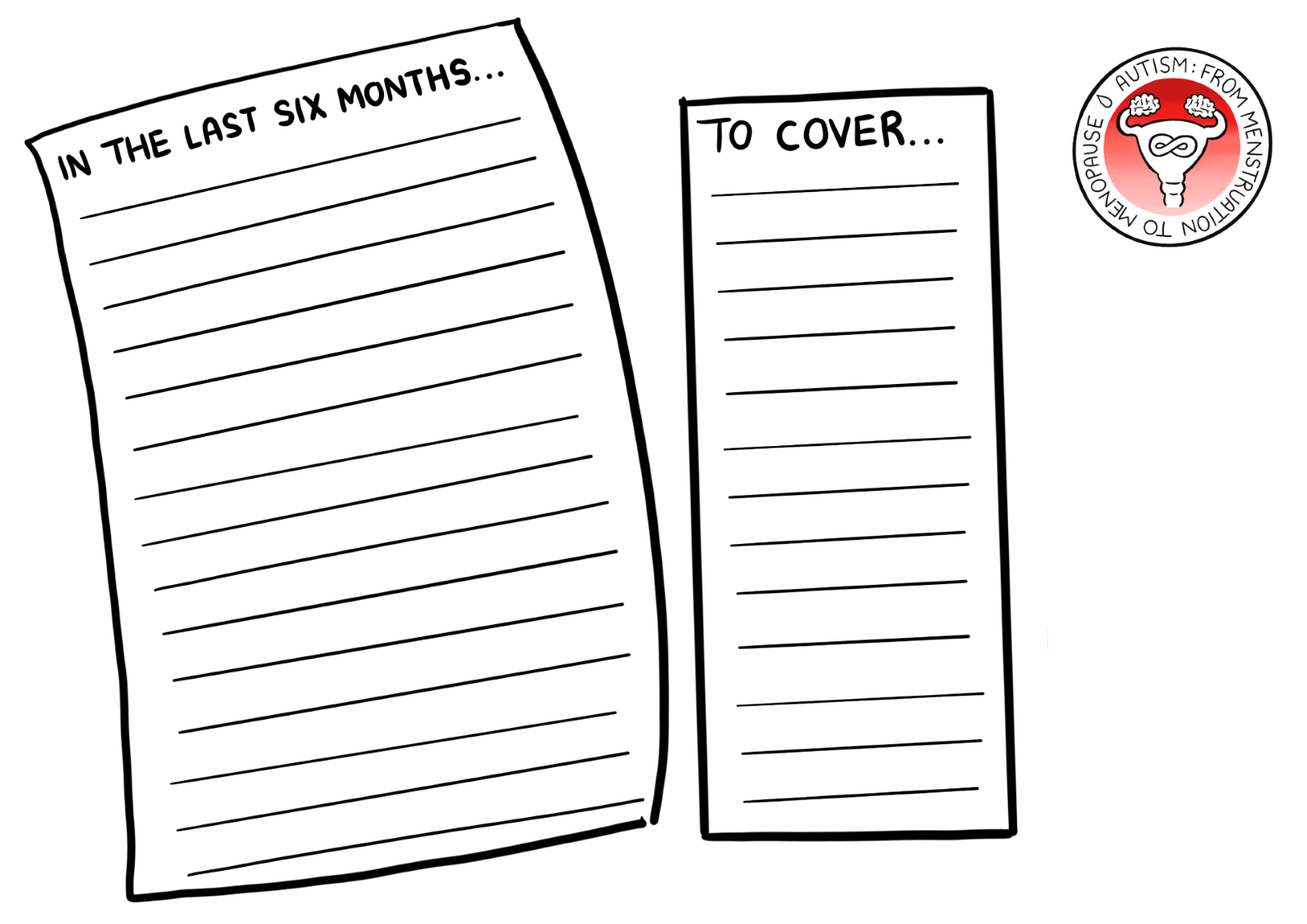
